# Verified translation of a legacy neuroimaging pipeline with AI coding agents: MaCRUISE in pure Python

**DOI:** 10.64898/2026.12.12.26370319

**Authors:** Adam M. Saunders, Gaurav Rudravaram, Kathleen M. Bartz, Scott D. Newsome, Sandra Cassard, Carolyn Koch, Zijie He, Daniel Moyer, Blake E. Dewey, Yuankai Huo, Ilwoo Lyu, Prasanna Parvathaneni, Jerry L. Prince, Bennett A. Landman

## Abstract

Legacy MRI analysis pipelines can depend on software stacks that are difficult to install and maintain. We present a case study using AI coding agents to translate the MaCRUISE cortical reconstruction pipeline for T1-weighted MRI and verify its numerical behavior. We record acceptance criteria before testing, compare individual stages with fresh runs of the original on identifical inputs, and compare the independently run workflows against the original’s scan–rescan variability. The Python implementation comprises about 67,000 lines of package code (1900 Git commits), installs with pip, and runs without MATLAB, Java or a container. Comparisons reproduced both TOADS tissue classification passes and MATLAB label refinement voxel for voxel on a human reference case. In the primary analysis, 9 participants each had 8 T1-weighted scans across scanners, scanner software versions and protocols. Among the 30 scans from eight participants that passed quality control in both workflows, the mean squared difference in cortical thickness between workflows was 1.34 times the original workflow’s scan–rescan mean squared difference (95% CI 0.38–2.73). None of the five measures met the prespecified criterion for equivalence. In a traveling cohort of 14 participants (5 control subjects and 9 people with multiple sclerosis) processed independently at a second site, cortical surfaces from the two workflows on the same image were closer (average symmetric distance 0.21–0.24 mm) than the original’s surfaces from two scans in one visit (0.31–0.37 mm). PyMaCRUISE project code is available under Apache-2.0.

## 1. Introduction

Neuroimaging pipelines can outlast the software environments in which they were developed. For over a decade, MaCRUISE (Huo et al., 2016b) has integrated multi-atlas segmentation with TOADS (topology-preserving anatomy-driven segmentation) tissue classification and CRUISE (cortical reconstruction using implicit surface evolution) (Han et al., 2004; Bazin and Pham, 2007a). MaCRUISE produces inner, central and outer cortical surfaces, cortical thickness and surface-refined anatomical labels using MATLAB and the MIPAV (Medical Image Processing, Analysis, and Visualization) and JIST (Java Image Science Toolkit) stack (McAuliffe et al., 2001; Lucas et al., 2010) and is now primarily distributed as a container. There are multiple modern alternatives for cortical surface reconstruction. FreeSurfer (Fischl, 2012) is source available, but not OSI-approved. FastSurfer (Henschel et al., 2020) is Apache-2.0 Python but calls FreeSurfer. Nighres (Huntenburg et al., 2018) provides CRUISE in Python but wraps the Java CBS Tools. CAT12 (Gaser et al., 2024) and BrainSuite (Shattuck and Leahy, 2002) are GPL but need MATLAB or compiled code. CIVET (Kim et al., 2005) is licensed for non-commercial use only. Deep-learning methods such as TopoFit (Hoopes et al., 2022a) fit a white-matter surface, but states no license. None provides CRUISE-family reconstruction, from T1 image to cortical surfaces and thickness, in pure Python under an open-source license. Moreover, the methods ported in PyMaCRUISE (gradient vector flow, topology-preserving geometric deformable models, CRUISE, TOADS and Lesion-TOADS with their atlases and topology correction, and MaCRUISE itself (Xu and Prince, 1998; Han et al., 2003, 2004; Bazin and Pham, 2007a, 2008, 2007b; Shiee et al., 2010; Huo et al., 2016b,a)) have been cited 6,092 times in total (OpenAlex, December 2026). Hence, maintaining MaCRUISE for continued open-source use and extension using pure Python addresses a specific research need.

AI coding agents can translate source, but the translated code and its tests can share the same interpretation error. Here, we study how executable reference comparisons can reveal errors translation as well as hidden legacy errors. Our contributions are:

1. A verification protocol for agent-driven translation of an imaging pipeline: original code as ground truth, acceptance tolerances fixed before comparison, stage comparisons that localize differences, and a cohort comparison (Section 2).
2. PyMaCRUISE: a pure-Python, pip-installable reimplementation of the MaCRUISE workflow, from a T1, a label map, and a brain mask to tissue classes, cortical surfaces, thickness and refined labels, with no MATLAB or Java at run time (Section 3).
3. Two validation studies: a formal equivalence test against the original’s rescan variability in the 72 T1-weighted MRI scans of 9 participants, with targeted reruns that isolate the effect of the brain mask, and a surface-level replication in an independently processed traveling cohort (Section 4).

## 2. Verification

We used OpenAI Codex (Sol/Luna), Anthropic Claude (Opus/Sonnet), and Google Gemini (Auto) during development in an interactive manner depending on quota availability (“Pro” level accounts for all plans). One model was asked to keep going until its quota was exhausted, and the next model was then asked to continue. The repository plan organized the translation into components and recorded the original source, dependencies, test inputs and acceptance criteria for each. Coding agents inspected the MATLAB entry points and Java classes, implemented Python stages and deterministic synthetic fixtures, and recorded results against the original in dated reports. From the perspective of the agents, a row in the acceptance table was closed only after its stated checks passed and the test command, outcomes and tested revision were recorded. The human project owner set the scope, approved source choices and tolerances, and controlled access to human reference inputs (CC-0 datasets from OpenNeuro) prior to beginning. The method was not permitted access to the validation cohorts during porting.

Ground truth was defined as the behavior of the original, obtained from fresh runs of the MaCRUISE MATLAB code (SVN revision 9360) and its VandyCRUISE and MIPAV/JIST Java stages, with source versions, input hashes, parameters, grids and stopping rules recorded. Tolerances were fixed before comparison: per-label Dice *≥* 0.97 for segmentation and, for surfaces in RAS millimeters, a symmetric mean nearest-surface distance *≤* 0.01 mm and Hausdorff distance *≤* 1 mm. Anatomical checks (topology, nesting, ribbon support, thickness bounds) were qualitative.

To localize a difference, original and port were given the same saved inputs for one stage. Exact agreement was required for discrete outputs. Where rounding changed a discrete decision, such as iso-surface case selection or queue ordering, the port followed the original’s single-precision arithmetic and operation order. Once every stage passed, the composed workflow was assessed separately from shared starting inputs.

## 3. Methods

PyMaCRUISE takes a T1-weighted MRI, a whole-brain label image in the 133-label BrainCOLOR protocol (the multi-atlas segmentation used by MaCRUISE (Huo et al., 2016b)) and a binary brain mask on the T1 grid. Unlike the original, it does not strip the skull itself; the mask can come from any brain extraction method. Ten restartable stages follow the original’s order: N4 bias correction through ANTsPy, with the fit region selectable between all voxels (the current ANTs default) and the historical automatic Otsu mask; preprocessing (masking and the original’s windowed-sinc axial resampling); a first TOADS tissue-classification pass; dura removal; a second TOADS pass; tissue and atlas preparation for CRUISE; the CRUISE core (anatomically consistent enhancement (ACE) of sulci, a gradient vector flow (GVF) field, and evolution of the inner, central and outer level sets with a topology-preserving geometric deformable model (TGDM)); surface extraction and thickness; surface-guided refinement of the labels; and export of all products to the native T1 grid. The source-specific algorithms are ported from the MATLAB and Java sources; generic operations use NiBabel, NumPy and SciPy, and Numba compiles the voxel loops. To pass information between agents, each stage wrote its products, log and provenance to a numbered attempt directory, and a run manifest records input hashes, settings and stage status, so that a resumed run verifies completed stages and skips them. Note: A white matter lesion-aware PLUS workflow exists in the package but is validated separately.

We assessed whether PyMaCRUISE and MaCRUISE were equivalent for mean cortical thickness, gray matter (GM), white matter (WM), cerebrospinal fluid (CSF) and the WM/GM volume ratio. The original MaCRUISE v3.2.0 container and PyMaCRUISE 0.1.6 (BASE workflow, default settings) each processed every T1 from the same SLANT-TICV label map. The original computed its own multi-atlas brain mask. PyMaCRUISE requires a binary brain mask from any source; here we supplied SynthStrip masks in the primary analysis, and selected scans were also rerun with the original’s own mask. The original’s own variability was measured from the cohort’s repeat structure.

### Data: Upgrad

The Upgrad study comprised 9 participants who were each scanned in 4 sessions, two sessions on each of two scanner configurations (A and B). Each session contained two 1 mm isotropic 3D MPRAGE T1-weighted scans (170 *×* 256 *×* 256) that differed slightly in echo time: T1-w(4.6) (TE 4.6 ms, TR 8.9 ms) and T1-w(3.7) (TE 3.7 ms, TR 8.0 ms), giving 72 T1s in 36 sessions; 25 of the 36 T1-w(4.6) scans were acquired oblique, tilted 2–8° from the scanner axes. The design separated three sources of variation: protocol (T1-w(4.6) vs. T1-w(3.7), same session), rescan (two sessions on one configuration) and platform.

### Data: Traveling cohort

The traveling cohort comprised a private, clinical trial dataset, where all processing was completed at the contributing site (Mowry et al., 2025). Fourteen participants, including five healthy controls and nine people with multiple sclerosis with stable condition, underwent a 3-month scan–rescan protocol: an initial scanning session at the home site, 3–5 sessions at various US-based sites (nine in total), and a final session at the home site. Due to external reasons beyond the study’s control, some subjects did not complete the full protocol. The available data comprised 128 T1s from 67 visits, 61 of which (122 T1s) had both a scan and a rescan. Voxel sizes ranged from 1 mm isotropic to 0.47 *×* 0.47 *×* 0.5 mm. The contributing site ran the original MaCRUISE and PyMaCRUISE on every T1 (original outputs were not available for 9) with its own input preparation and supplied pairwise surface metrics. Its brain masks for PyMaCRUISE came from HD-BET (Isensee et al., 2019) rather than SynthStrip, so this cohort also tests PyMaCRUISE with a binary mask from a different brain extraction method. Importantly, analyses were performed independently from development of PyMaCRUISE (without the use of any agent or agent generated harness), and thickness and tissue volumes were not part of this exchange.

Scans from the Upgrad study were reformatted into BIDS (Gorgolewski et al., 2016). Brain masks were computed with SynthStrip (Hoopes et al., 2022b) (`nipreps-synthstrip model synthstrip.1.` , 1 mm border, largest connected component, holes filled) and included the surrounding CSF. SynthStrip is distributed with FreeSurfer; it was used only to prepare inputs and is not a PyMaCRUISE dependency. Label images (133 BrainCOLOR labels) came from the SLANT-TICV v1.2 container(Huo et al., 2019), run once per T1 before MaCRUISE and written on the native T1 grid; the original and PyMaCRUISE read the same label file (the original’s stored copy of its input labels was identical voxel for voxel).

A scan failed QC in a pipeline when its mean cortical thickness was more than three robust standard deviations below that pipeline’s median for the same acquisition (T1-w(4.6) or T1-w(3.7)), or its cerebral WM/GM volume ratio lay more than three above it; port–original comparisons used scans passing in both pipelines. Bias is the mean of participant–mean differences with a *t* interval (*k −* 1 df); *t* and Wilcoxon signed-rank tests use participant means, Holm-adjusted over the five measures; limits of agreement are the Bland–Altman limits for repeated measures; agreement is ICC(A,1). For variability by source, each pair difference is expressed as a percentage of the pair mean: port–original, and within one pipeline the protocol change (T1-w(4.6) vs. T1-w(3.7), same session), rescan (two sessions on one configuration) and platform (configuration A vs. B). We report the ratio of mean squared pair differences, MSD_port*−*orig_ */* MSD_source_. This measure includes systematic offsets. Equivalence is tested with two one-sided *t*-tests (TOST, each at *α* = 0.05). Intervals for ICC and mean squared difference ratios come from 5,000 bootstrap resamples of participants. In the traveling cohort, the contributing site computed for each pair of inner, central or outer surfaces the average symmetric surface distance (ASSD) and the surface areas; surfaces from different scans were compared after rigid registration of the two T1s. Registrations with post-registration intensity correlation below 0.8 failed (all had correlation *≤* 0.5 and ASSD 5–19 mm) and were excluded; same-visit registrations all exceeded 0.93. PyMaCRUISE’s reproducibility was compared with the original’s on the pairs available in both pipelines.

## 4. Results

On identical human inputs, both TOADS classifications, the final dura-removal mask and MATLAB label refinement matched the reference voxel for voxel. The symmetric mean surface distance was at most 1.41 *×* 10^*−*4^ mm across the three delivered TGDM surfaces. The surface comparison used the same extractor on both sets of level fields. PyMaCRUISE also reproduced the original’s per-vertex thickness exactly on two scans when given the original meshes. ACE reproduced the enhanced GM and thinned skeleton arrays exactly. Only the first of three GVF components was exported, so the comparison was limited to that component over the retained voxels. The stage reports and reference harnesses are in the PyMaCRUISE repository (link withheld for review). All commits from the development process are preserved. The PyMaCRUISE main-branch history contains 1,925 commits from the first port commit on September 27 through October 19, 2026. This count includes implementation, tests, reports, and documentation. PyMaCRUISE project code is released under Apache-2.0. The original notices are retained where available.

### Upgrad

The primary comparison used the T1-w(4.6) scan of each session. Of these 36 scans, 30 from 8 participants passed QC in both pipelines; the 6 failures came from two participants (all four sessions of one, both configuration-B sessions of another), and 3 failed in both pipelines, with cortical gray matter labeled as white matter by TOADS in both implementations (Figure 1). In QC-pass scans (Table 1) cerebral GM and WM volumes agreed closely (ICC 0.98 and 0.92; PyMaCRUISE +1.5 % and +3.6 %), and the WM/GM ratio did not differ (*p*_*W*_ = 0.30).

**Table 1:** PyMaCRUISE versus the original MaCRUISE on the Upgrad study’s T1-w(4.6) scans passing QC in both pipelines (30 scans, 8 participants). Bias = PyMaCRUISE *−* original, mean of participant means, with t-based 95% CI below; LoA = Bland–Altman 95% limits for repeated measures; ICC(A,1) with participant-bootstrap CI; *p*_*W*_ = Wilcoxon signed-rank on participant means, Holm-adjusted. Bias and LoA are in the units of each measure (mm for thickness, mL for volumes; the WM/GM ratio is unitless). Volumes from the second TOADS pass. ^*a*^Both pipelines: mean closest-point distance from inner-surface vertices to the outer surface (the original’s definition).

| Measure | Original<br>mean (SD) | PyMaCRUISE<br>mean (SD) | Bias<br>[95% CI] | LoA | ICC(A,1)<br>[95% CI] | *p<sub>W</sub>* |
|---|---|---|---|---|---|---|
| Thickness (mm)<sup>*a*</sup> | 2.53 (0.22) | 2.44 (0.24) | −0.08<br>[−0.16, −0.01] | −0.34, 0.16 | 0.79<br>[0.42, 0.92] | 0.039 |
| Cerebral GM (mL) | 692 (88) | 703 (93) | 9<br>[−3, 21] | −23, 45 | 0.98<br>[0.88, 0.99] | 0.297 |
| Cerebral WM (mL) | 515 (83) | 534 (93) | 19<br>[2, 36] | −40, 80 | 0.92<br>[0.74, 0.98] | 0.039 |
| CSF (mL) | 219 (29) | 243 (25) | 23<br>[6, 40] | −37, 84 | 0.26<br>[0.07, 0.42] | 0.117 |
| WM/GM ratio | 0.749 (0.115) | 0.766 (0.125) | 0.019<br>[−0.008, 0.045] | −0.086, 0.120 | 0.90<br>[0.37, 0.98] | 0.297 |

**Figure 1:**
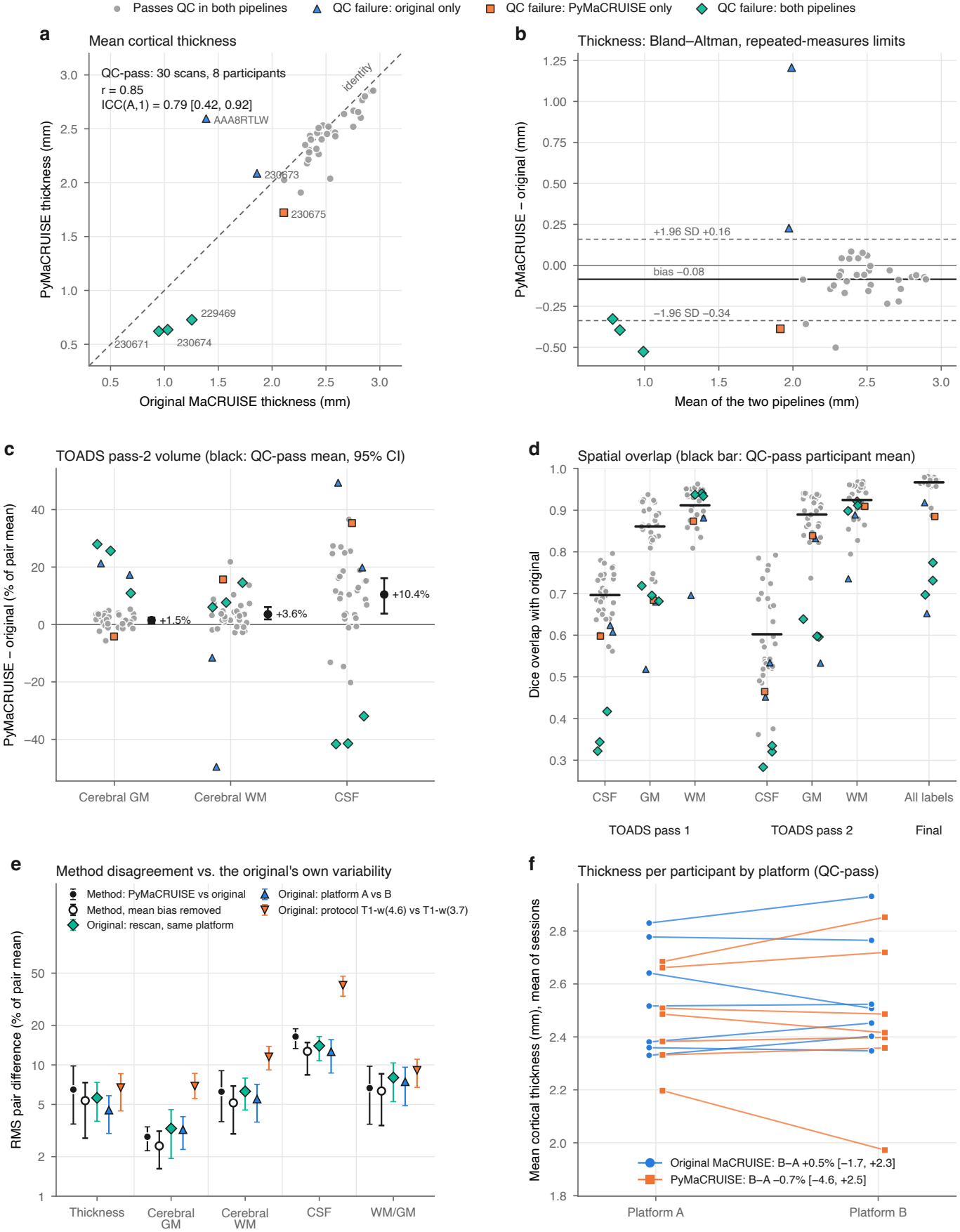
PyMaCRUISE vs. the original MaCRUISE on the 36 T1-w(4.6) Upgrad scans (9 participants). (a) Mean cortical thickness; QC failures labeled. (b) Bland–Altman plot of thickness; repeated-measures 95 % limits from QC-pass scans. (c) Relative difference in second-pass TOADS volumes (black: QC-pass mean). (d) Dice per tissue after each TOADS pass and for the final labels (black: mean of participant means). (e) RMS pair difference by source of variation (log scale): port vs. original (black; hollow: bias removed) against the original’s rescan, platform and protocol variability. (f) Thickness per participant and scanner configuration (mean of two sessions). Error bars: participant-bootstrap 95 % CI. Color and marker shape in (a)–(d): QC verdict.

For cerebral GM, WM and the WM/GM ratio, port–original differences were no larger than the original’s own rescan differences on one configuration (mean squared difference ratios 0.75, 0.99 and 0.69) and comparable to its variability between configurations (0.72– 1.37; Table 2, Figure 1e). Thickness disagreement was comparable to rescan variability (ratio 1.34, 0.38–2.73) and CSF disagreement somewhat larger (1.38, 0.75–2.59). Changing the T1 protocol within a session moved the original more than porting did (ratios 0.17–0.94 across the five measures). Equivalence within the pre-specified margin of half the original’s within-participant retest SD was not shown for any measure (TOST *p ≥* 0.34; margins 1.2–4.9 %), reflecting both systematic offsets and uncertainty with eight participants. PyMaCRUISE’s own rescan variability matched or was below the original’s for GM, WM and CSF (ratios 0.52–1.08) and was higher but not clearly so for thickness (1.34, 0.41–3.19). PyMaCRUISE responded more strongly to the protocol change: from T1-w(4.6) to T1-w(3.7) its WM/GM ratio fell by 15.1 % against 5.9 % for the original, and its cerebral GM rose by 3.0 % where the original’s fell by 4.8 %.

**Table 2:**
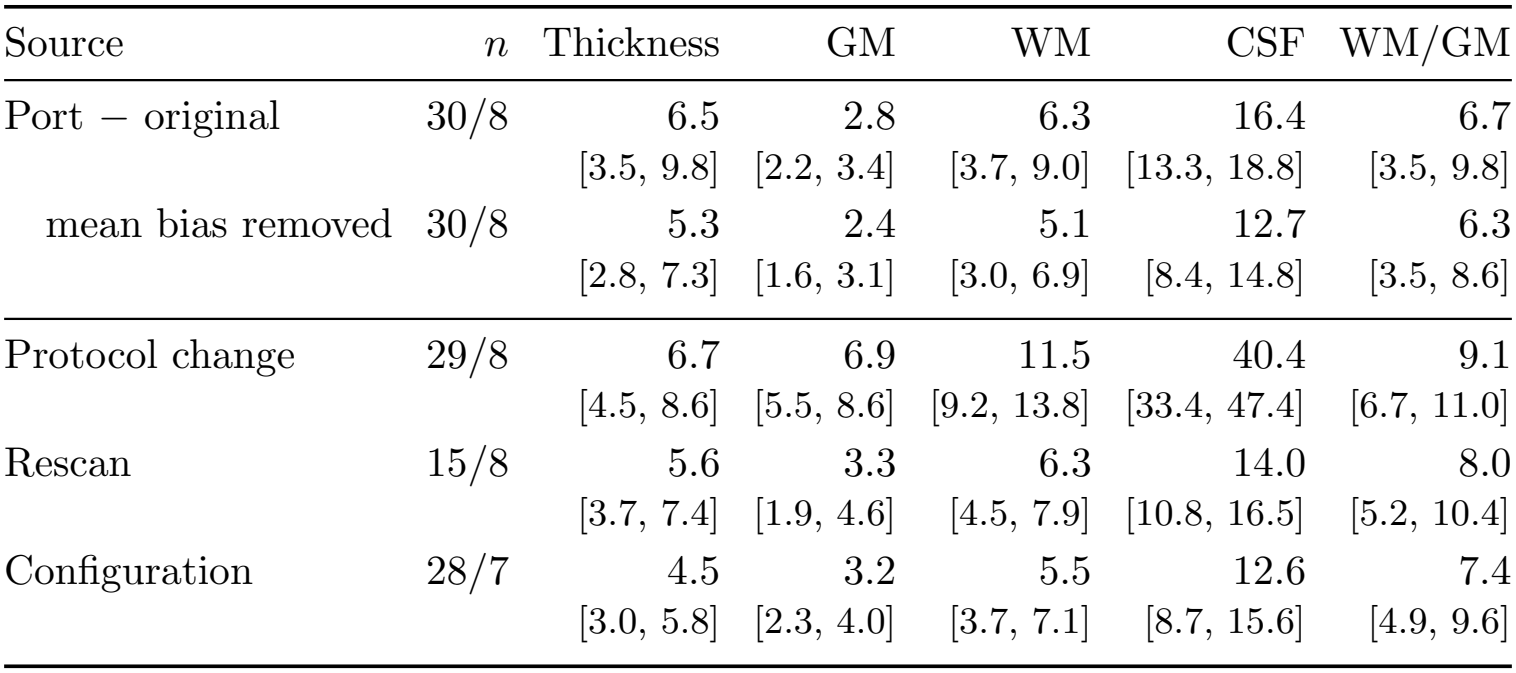
Port–original disagreement compared with the original MaCRUISE’s own variability in the Upgrad study (QC-pass scans). Root mean square paid difference (% mean with 95% CI). Method: the same scan through both pipelines; the other rows are pairs of scans through the original pipeline. Protocol compares T1-w(3.7) with T1-w(4.6), rescan uses one scanner configuration, and configuration compares A with B. Pairs/participants are in the second column.

At the median, the pipelines differed by scattered voxels along tissue boundaries (Figure 2). In the worst scan for thickness, WM, the WM/GM ratio and the refined labels (*−*22, +22 and +24 %; Dice 0.887), PyMaCRUISE labeled parts of the lateral frontal and occipital cortex as white matter, moving its inner surface outward; the same participant’s other configuration-B session ranked second on each. CSF differences lay almost entirely at the outer brain boundary. Rerunning selected scans with the original’s brain mask removed most of these differences: on the second-worst T1-w(4.6) session, with the original’s mask and N4 fit region, CSF, WM and voxelwise thickness differences fell from +27, +14 and *−*25 % to +1, +1 and *−*1 % (final-label Dice 0.905 to 0.984), and on three T1-w(3.7) sessions the cerebral GM difference fell from up to +25.4 % to within 1.6 %.

**Figure 2:**
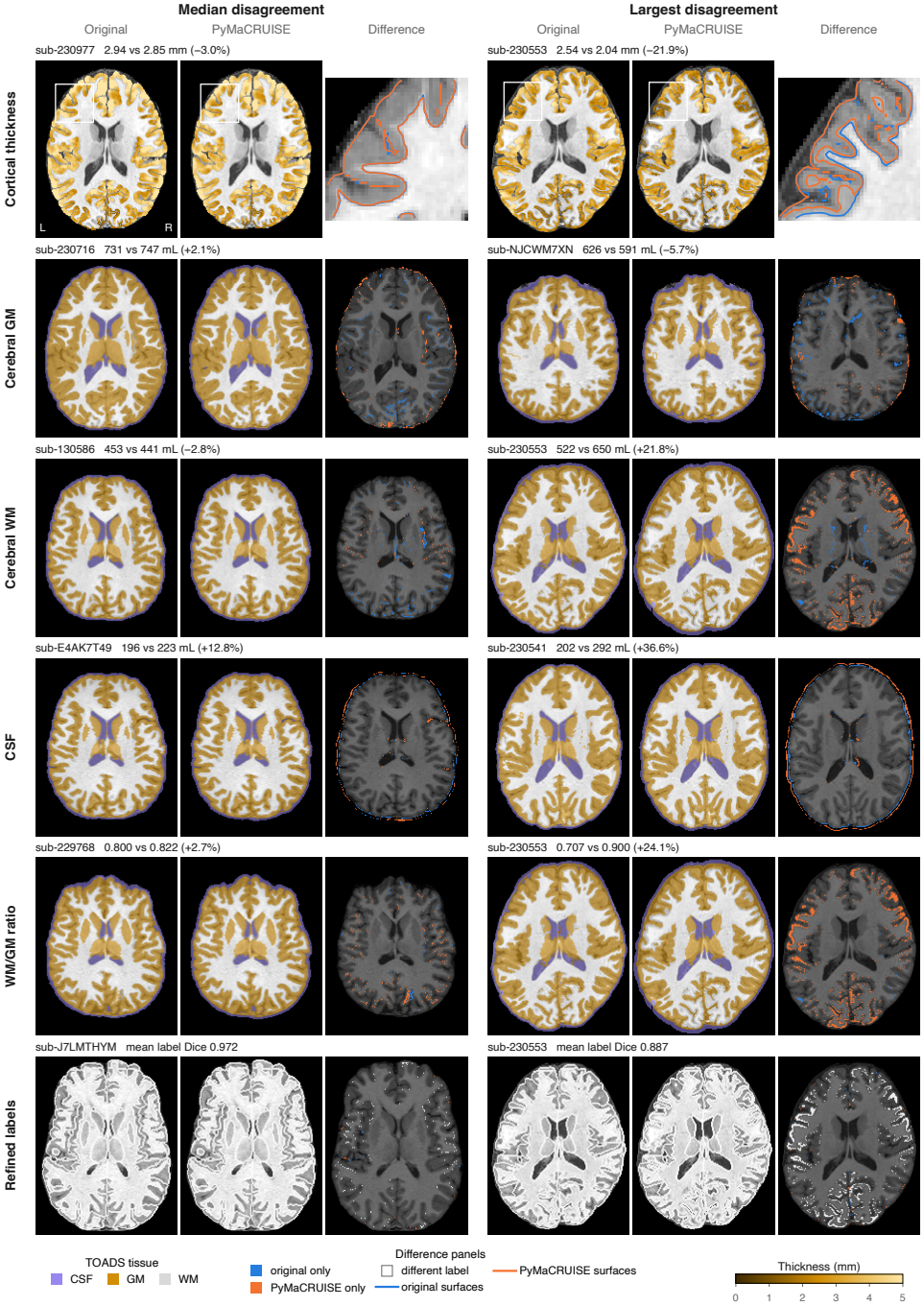
Segmentations behind each agreement measure in the Upgrad study, for the QC-pass T1-w(4.6) scan with the median (left) and largest (right) absolute PyMaCRUISE*−*original difference; headers give both values and their relative difference. One axial slice at the same anatomical level per scan; left is on the left. Tissue rows: second-pass TOADS CSF, GM and WM on the N4-corrected T1, marking voxels of that tissue in the original only (blue) or PyMaCRUISE only (orange); for the WM/GM ratio, voxels labeled WM by one pipeline and GM by the other. Thickness row: each pipeline’s voxelwise thickness, with both pipelines’ inner and outer surfaces in the boxed 40 mm window. Label row: refined-label boundaries; voxels labeled by one pipeline only (blue, orange) or assigned a different structure (white).

### Traveling cohort

Of 128 T1s processed by both pipelines, 107 produced surfaces in both, 19 in neither, 1 in port only and 1 in original only; all 21 failures (joint and independent) had 0.47 mm in-plane voxels. Five runs that produced no surfaces in the site’s first delivery (four PyMaCRUISE, three of them 1 mm isotropic, and one original) completed when rerun, the PyMaCRUISE runs with version 0.1.7. On the same image, PyMaCRUISE’s inner, central and outer surfaces lay 0.22, 0.24 and 0.21 mm from the original’s on average (Table 3), less than the original’s own same-visit rescan distance (ASSD ratios 0.71, 0.74 and 0.57, 95 % CI upper limits 0.86, 0.85 and 0.61; smaller in 12, 12 and 14 of 14 participants), its repeat-visit distance on the home scanner (ratios 0.68, 0.70 and 0.53) and its between-scanner distance (0.41, 0.41 and 0.32). A larger inner surface was in the same direction as PyMaCRUISE’s larger WM volume in Upgrad.

**Table 3:** Surface agreement in the traveling cohort (14 participants, 67 visits, 128 T1s, 119 of them processed by both pipelines at the contributing site). ASSD = average symmetric surface distance; area = root-mean-square signed surface-area difference, % of the pair mean (means over participant means). Rescan, repeat-visit and between-scanner rows use pairs available in both pipelines.

|  |  | ASSD (mm) |  |  | Area (%) |  |  |
| Pairs | *n* | Inner | Central | Outer | Inner | Central | Outer |
|---|---|---|---|---|---|---|---|
| Port − original | 107/14 | 0.22 | 0.24 | 0.21 | 3.3 | 2.5 | 2.1 |
| Original rescan | 50/14 | 0.31 | 0.33 | 0.37 | 1.4 | 1.7 | 1.6 |
| PyMaCRUISE rescan | 50/14 | 0.33 | 0.33 | 0.37 | 1.9 | 1.7 | 1.7 |
| Original repeat-visit | 11/11 | 0.34 | 0.36 | 0.41 | 2.4 | 1.9 | 1.8 |
| PyMaCRUISE repeat-visit | 11/11 | 0.37 | 0.38 | 0.41 | 2.9 | 2.3 | 1.9 |
| Original between scanners | 72/13 | 0.54 | 0.60 | 0.66 | 7.1 | 8.9 | 13.8 |
| PyMaCRUISE between scanners | 72/13 | 0.55 | 0.60 | 0.66 | 6.3 | 8.0 | 13.5 |

## 5. Discussion and limitations

Executable reference comparisons exposed errors at several levels. The MATLAB label-refinement check revealed a counting convention the translation had missed, while the cohort comparison exposed a mismatch in the definition of mean thickness. The original container also returned normally for two scans without producing the required outputs. Together these observations motivate recording which products were produced, comparing named quantities with the same definition and testing the full workflow even when individual stages agree.

On the primary T1-w(4.6) sample, port–original disagreement was comparable to original rescan variability for cerebral GM, WM, the WM/GM ratio and cortical thickness. All five measures failed to establish equivalence within half the original’s retest standard deviation. This cohort compared workflows as used, with a different brain extraction method in each. In the targeted T1-w(4.6) and T1-w(3.7) reruns, substituting the original mask reduced several large discrepancies more than changing the N4 fit region. These reruns isolate preprocessing effects in selected scans. A cohort-wide matched-mask comparison would be needed to quantify how much of the overall difference is attributable to the mask. The traveling cohort, run by another group with its own inputs and HD-BET rather than SynthStrip brain masks, reproduces the surface-level picture: the two workflows’ surfaces on one image are closer than the original’s surfaces from two scans in one visit, and PyMaCRUISE’s central and outer surfaces are as reproducible as the original’s across rescans, visits and scanners. Its inner surfaces are slightly less reproducible within a visit and between home visits and differ systematically in area. The contributing site supplied surface metrics only, so it does not test thickness or volumes, and both workflows failed on most of its 0.47 mm in-plane scans.

To conclude, the AI-based port of MaCRUISE resulted in a modern implementation that is highly simliar to the original. Many of the individual tool validations are binary identical to pre-Python version (see the repository validation notes). However, variations in registration (note failures), skull removal (HD-BET vs. SynStrip), and bias correction (N4 settings) were associated with statistically significant differences with small effect sizes. Transition to modern implementations would be provide a drop in replacement for prior toolkits while supporting modern capabilities (e.g., compressed VTK XML file formats), but consideration of careful program differences would be necessary when directly comparing across implementation. This is akin to the consideration required when comparing across software versions of traditional tools

## Data Availability

Data are not available, but the full source code is.

## Acknowledgments

This work was supported by the National Institute of Biomedical Imaging and Bioengineering of the National Institutes of Health under award R01EB017230. We use generative AI to create code based on prior implementations and task descriptions. Additionally, generative AI technologies have been employed to assist in structuring analyses and document preparation, including tex formating, generation of tex tables from computed results, layout of figures (not synthesis of figure content), transcription of text from dictation, language review, AI manuscript pre-review, and to validate references. We concur that our use of LLM is borderline use with respect to the MIDL instructions released November 24, 2026, and we approached the MIDL 2027 PC for approval to submit this document. It is imperative to highlight that the conceptualization, ideation, and all prompts provided to the AI originate entirely from the authors’ creative and intellectual efforts. We take accountability for the review of all content generated by AI (both the generated pyMaCRUISE code and this manuscript) in this work.

